# Knowledge, attitudes, and reported frequencies of medico-legal issues among nurses and patients at Sunyani Teaching Hospital, Ghana: a cross-sectional study of self-reported patient health outcomes

**DOI:** 10.64898/2026.12.21.26371180

**Authors:** Augustine Amoah, Emmanuel Amankwaah, Linda Takyiwaa Agyei, Hannah Agyei, Felicia Frimpomaa, Albert Henyo, Ba-Etilayoo Atinga, Kenneth Afful Adjei

**Affiliations:** Department of Nursing, School of Sciences, University of Energy and Natural Resources, Sunyani, Ghana; Department of Nursing, College of Nursing and Allied Health Sciences, Saint Paul University, Manila, Philippines

## Abstract

**Background:** Medico-legal issues, including informed consent, confidentiality, documentation, medication safety, and patient autonomy, are important determinants of patient safety, trust, and quality of care. Evidence on these issues from the perspectives of both nurses and patients remains limited in Ghana. This study assessed nurses’ and patients’ knowledge, attitudes, and reported experiences of medico-legal issues, and their perceived implications for patient outcomes at Sunyani Teaching Hospital (STH), Ghana.

**Methodology:** A hospital-based descriptive cross-sectional survey was conducted among 187 nurses and 290 patients at STH, recruited by proportional quota (convenience) sampling. Data were collected using two structured, pretested questionnaires. Each knowledge item was scored 1 (correct) or 0 (incorrect/unsure), and the total knowledge score was analysed as a continuous variable. Groups were compared with Mann–Whitney U and Kruskal–Wallis tests (t-tests and ANOVA as sensitivity analyses), trends with Spearman correlation, and associations between knowledge score and reported incidents with logistic regression. Attitude items were analysed individually. We set statistical significance at p < 0.05.

**Results:** Nurses demonstrated moderate overall medico-legal knowledge (mean score 3.12/5, SD 1.00). Knowledge was strongest for patient autonomy (82.4%) and documentation (72.7%), but weaker for disclosure to third-party payers (30.5%) and emergency consent (52.9%). Patient knowledge of rights was lower (mean score 1.70/3, SD 0.89) and higher with higher educational level (p = 0.010); only 31.7% were aware of a formal complaint procedure. Most nurses (69.0%) agreed that they are obliged to report a colleague’s clinical error or near-miss, and 64.7% rejected the view that an error causing no visible harm need not be disclosed (26.2% agreed with it). Among patients, 59.7% feared poor treatment if they challenged care, and 49.0% believed mistakes should be “left to God.” Commonly reported issues included medication errors, procedures before documented consent, privacy breaches, falls, care given without explanation, and delayed emergency response. Of respondents who reported at least one incident, 75–79% of nurses and 43–53% of patients reported that incidents had led to prolonged stay, clinical worsening or pain/complications, or extra costs.

**Conclusion:** Medico-legal concerns were commonly reported by nurses and patients at STH, alongside self-reported adverse consequences. Strengthening legal education for nurses, establishing non-punitive incident-reporting systems, enhancing patient-rights education, and improving the visibility of accessible complaint mechanisms are important for fostering safer, transparent, and accountable healthcare delivery.

**Recommendation:** The study recommends regular medico-legal training for nurses, improved patient education, stronger complaint systems, and more transparent institutional policies to reduce medico-legal risks and improve quality of care.

## Introduction

Healthcare delivery worldwide is undergoing a profound paradigm shift driven by expanding legal frameworks, evolving patient safety protocols, and heightened public awareness regarding fundamental patient rights [1, 2]. Medico-legal issues, encompassing medical malpractice, professional negligence, informed consent, patient confidentiality, bodily autonomy, and clinical documentation, have transitioned from peripheral risk-management concerns to central determinants of healthcare quality, health equity, and clinical outcomes [1, 2]. In modern healthcare ecosystems, the intersection between legal standards and clinical practice directly governs provider-patient interactions, clinical decision-making, and institutional trust [1, 2]. However, the operationalization of these legal standards often manifests differently across varying resource settings [3].

In sub-Saharan Africa, rising medical litigation, expanding access to information, and shifting socio-cultural expectations have increasingly strained public health infrastructure [3]. In recent years, public health advocacy, increased health literacy, and media coverage of adverse medical events have empowered patients to assert their legal rights [3]. Consequently, public health facilities throughout the region face an escalating surge in malpractice claims, regulatory inquiries, and formal complaints [3]. This legal transformation presents acute challenges in low-resource settings, where severe workforce shortages, heavy patient loads, inadequate equipment, and systemic resource constraints frequently compromise compliance with optimal legal and ethical standards [3].

In Ghana, recent high-profile clinical incidents have brought public scrutiny regarding emergency care delivery, healthcare accountability, and institutional compliance with statutory legal frameworks to an all-time high [4, 5]. A notable catalyst occurred in February 2026, when national outrage and regulatory investigations by the Health Facilities Regulatory Agency (HeFRA) were triggered after a 29-year-old engineer tragically died following emergency admission refusals across three major public hospitals in Accra [4, 5]. The incident resulted in the interdiction of clinical staff and severe regulatory sanctions, underscoring systemic vulnerabilities in emergency triage, patient rights enforcement, and provider accountability [4, 5]. Similar incidents across regional and tertiary health facilities across Ghana have eroded public trust in health systems and heightened provider anxiety regarding civil and criminal liability [4, 5].

At Sunyani Teaching Hospital (STH), a major referral and tertiary teaching facility serving the Bono, Bono East, Ahafo, and neighboring regions, these national medico-legal realities carry significant operational, clinical, and financial ramifications [6]. As a major regional referral node handling high-acuity cases and complex clinical emergencies, STH operates under intense clinical pressure. The financial strain of medico-legal vulnerabilities is particularly evident; for example, the facility spent GHS 150,000 resolving negligence-related damages and out-of-court settlements in 2023 alone [6]. Beyond direct monetary costs, unresolved medico-legal challenges at the facility level risk compromising clinical quality, prolonging patient stays, and straining provider-patient relations [6].

Nurses, who constitute the vast majority of the clinical workforce and provide direct, continuous bedside care, operate at the immediate frontline of these medico-legal encounters [7, 8]. In clinical practice, nurses are legally and ethically obligated to adhere to scope-of-practice boundaries, execute accurate medication administration, maintain meticulous clinical documentation, protect patient privacy, and ensure valid informed consent [7, 8]. However, when operating under fear of litigation or administrative sanctions, nurses frequently adopt defensive nursing practices [7, 8]. Defensive nursing includes excessive caution in decision-making, hyper-fixation on defensive charting at the expense of direct patient contact, or reluctance to perform necessary high-risk procedures or advocate for patients in complex clinical scenarios [7, 8]. Far from preventing errors, defensive behaviors can paradoxically impair care delivery, delay life-saving interventions, and lead to adverse health outcomes [7, 8].

Concurrently, the attitudes and behaviors of healthcare recipients play a critical role in the medico-legal ecosystem [9, 10, 11]. While patient empowerment and legal literacy are essential for active healthcare participation, many patients in Ghanaian health settings continue to navigate complex socio-cultural and structural barriers [10, 11]. Misconceptions regarding legal rights, fear of victimization or substandard care upon questioning providers, low awareness of institutional complaint channels, and fatalistic coping mechanisms (such as attributing medical errors to religious destiny rather than professional negligence) frequently lead to underreporting of adverse events [10, 11]. When patients suppress complaints or hesitate to disclose critical medical histories due to mistrust, clinical management is compromised, and systemic errors remain uncorrected [10, 11].

Despite these intersecting dynamics, empirical research examining medico-legal issues simultaneously from both provider and patient perspectives remains remarkably sparse in Ghana [10]. Existing local literature has predominantly focused on isolated dimensions, such as assessing nurses’ general awareness of the Patient Rights Charter [10] or evaluating patient health literacy in isolation [11]. Few studies have examined how provider legal knowledge, defensive attitudes, and patient rights awareness interact within a single tertiary health institution to impact tangible health outcomes.

This study directly addresses this empirical gap by conducting an integrated assessment of the knowledge, attitudes, and reported frequencies of medico-legal issues among both nurses and patients at Sunyani Teaching Hospital. By evaluating these dual perspectives, this study aims to describe self-reported consequences of medico-legal incidents for patient safety, physical complications, length of hospital stay, and financial burden, ultimately offering evidence to inform hospital policy, legal education, and clinical risk management in Ghana.

## Materials and methods

### Ethical considerations

Formal ethical clearance was obtained from the Committee for Human Research and Ethics (CHRE) at the University of Energy and Natural Resources (Ref: CHRE/AP/533/026; March 30, 2026) and the Research and Development Committee / Institutional Review Board of Sunyani Teaching Hospital (Ref: STH/RD/26/088; May 5, 2026). Written informed consent was obtained from all literate participants. For non-literate patient participants, the information sheet was read aloud in their native language and witnessed verbal/thumbprint consent was obtained. Anonymity and data confidentiality were strictly maintained throughout.

### Study Site

The study was conducted at Sunyani Teaching Hospital (STH), located in Sunyani, the regional capital of the Bono Region, Ghana. STH serves as the primary tertiary referral and teaching facility for the Bono, Bono East, Ahafo, and neighboring regions. The hospital offers a comprehensive range of specialist and general healthcare services, providing a dynamic environment with a large and diverse patient population as well as a substantial number of nursing staff across multiple clinical wards, specialized units, and outpatient departments. Recruitment and data collection took place between 6^th^ May, 2026 to 10^th^ June, 2026

### Research Design

This study utilized a quantitative methodology employing a descriptive cross-sectional survey design [12]. This approach enabled efficient data collection from a large sample to capture a snapshot of knowledge, attitudes, incident frequencies, and outcome impacts at a single point in time without inferring direct causality [12].

### Study population and sampling

The target population comprised two distinct groups: (1) practicing registered nurses, enrolled nurses, and nursing assistants with at least six months of clinical experience at STH, and (2) adult patients (aged 18 years and above) receiving inpatient or outpatient care at STH who were mentally alert and capable of providing informed consent.

Sample size was calculated using Yamane’s formula [13]:

- **Nurses:** From a total population of N = 352 nurses, a sample size of n = 187 was determined (e = 0.05).
- **Patients:** Yamane’s formula (e = 0.05) was applied separately to the inpatient stratum (N = 186; n = 127) and the outpatient stratum (N = 276; n = 163), giving a total target sample of n = 290 patients.

A two-stage proportional quota sampling approach based on convenience was used. In the first stage, nurses were grouped by clinical unit (Male/Female Medical, Male/Female Surgical, Allied, Private, Orthopedic, Accident & Emergency, and OPD) and patients as inpatients or outpatients, and quotas were allocated in proportion to the size of each group. In the second stage, eligible participants were approached consecutively during peak hours until each quota was filled.

### Data collection instruments

Data were collected using two parallel, structured questionnaires:

1. **Nurse Medico-Legal Assessment Questionnaire:** Adapted from the Knowledge, Attitudes, and Practices toward Healthcare Ethics and Law framework by Hariharan et al. (2006) [14].
2. **Patient Rights and Experience Questionnaire:** Developed based on the Ghana Health Service (GHS) Patient’s Charter [15, 16].

Both instruments contained sections evaluating sociodemographics, objective knowledge (five items for nurses and three for patients, each scored 1 for correct and 0 for incorrect/unsure), attitudes (four items for nurses and three for patients, on a 5-point Likert scale), and reported frequencies of medico-legal incidents (nurses: never, rarely, sometimes, frequently; patients: never, once, multiple times) with their perceived consequences. A pretest with 20 nurses and 20 patients was conducted at a separate health facility with similar characteristics to check clarity and validity; pretest data were excluded from the final analysis. Data collection was conducted electronically via the KoboCollect application deployed on android tablets. Questionnaires were self-administered for literate participants, while non-literate or assisted patients were guided by research assistants. Completed data were reviewed for completeness before being exported for processing.

### Data Analysis

Data were exported from KoboCollect and analysed in Python 3 (pandas, SciPy 1.18, statsmodels 0.15); the t-tests and one-way ANOVAs were cross-checked against the earlier IBM SPSS output and gave identical results. Each knowledge item was scored 1 (correct) or 0 (incorrect/unsure) and summed to give a total knowledge score (nurses 0–5; patients 0–3), which was treated as a continuous variable in all inferential analyses. For description only, knowledge was grouped as poor (<60% of the maximum score), moderate (60–79%) or good (≥80%); these groups were not used in any inferential test. Attitude items were analysed individually (agree = 4–5, neutral = 3, disagree = 1–2 on the Likert scale) because they address distinct topics. Descriptive statistics (frequencies, percentages, means, standard deviations, medians and interquartile ranges) summarised participant characteristics, knowledge, attitudes, and reported incidents. Knowledge scores were compared between two groups with the Mann–Whitney U test and across three or more groups with the Kruskal–Wallis test, with Welch’s t-test and one-way ANOVA as sensitivity analyses; associations with ordered characteristics (age group, experience, education) used Spearman’s rank correlation. Independent correlates of knowledge were examined with multiple linear regression using heteroscedasticity-robust standard errors. Associations between knowledge score and each reported incident or consequence (reported at least once vs never) were examined with logistic regression, with results given as odds ratios per one-point higher knowledge score, adjusted for sex, age group and years of experience (nurses) or sex, age group, education and inpatient/outpatient status (patients). For nurses, formal training was also included as a covariate. Chi-square tests were used only for associations between two categorical variables. Tests were two-sided with significance set at p < 0.05; analyses were exploratory, and Holm’s correction was applied to the 14 knowledge–incident models. Because the questionnaire asked about consequences only of respondents who had experienced incidents, the percentages for consequences use those reporting at least one incident as the denominator. The study is reported in accordance with the STROBE guidelines for cross-sectional studies [17].

### Validity And Reliability

The validity and reliability of the modified study instruments were examined before the main data collection. The nurse questionnaire was adapted from the validated framework developed by Hariharan et al., while the patient questionnaire was developed from core indicators of the Ghana Health Service Patients’ Charter. Both instruments were modified to suit the Ghanaian healthcare context and the specific medico-legal issues examined in this study. Content validity was assessed by experts in nursing research, nursing education, and healthcare ethics, who reviewed the relevance, clarity, comprehensiveness, and cultural appropriateness of the items. Face validity was assessed through a pre-test involving 20 nurses and 20 patients, and their feedback was used to refine unclear or ambiguous items. In the pre-test sample, Cronbach’s alpha was 0.84 for the nurse questionnaire and 0.79 for the patient questionnaire. In the main sample, internal consistency was high for the nurse incident-frequency items (α = 0.87) and the consequence items (nurses α = 0.84; patients α = 0.84), and moderate for the patient incident-frequency items (α = 0.53), but low for the knowledge items (Kuder–Richardson 20: nurses −0.01; patients 0.10) and the attitude items (nurses α = 0.42; patients α = 0.16). The knowledge items were designed to test distinct legal topics and the knowledge score is therefore a count of correct answers rather than a unidimensional scale, and the attitude items were analysed individually. Data from the pre-test were not included in the main analysis.

## Results

### Sociodemographic profiles

A total of 187 nurses and 290 patients completed the study.

- **Nurses:** The majority were aged 30–39 years (57.8%), female (59.4%), and held the rank of Nursing Officer (30.5%) or Staff Nurse (24.6%). Most nurses had 1–5 years (47.6%) or 6–10 years (38.0%) of active clinical experience. Only 31.6% had received formal training on healthcare law or the GHS Patient’s Charter, while 68.4% had no formal training.
- **Patients:** The patient sample had a balanced gender distribution (50.3% male, 49.7% female). Educational levels varied: 31.4% SHS/O-Level/A-Level, 25.9% no formal education, 22.1% Primary/JHS, and 20.7% Tertiary. Inpatients (n = 127) spent a mean of 4.51 days (SD = 3.87; median 3, IQR 2–5) in the hospital.

### Knowledge of medico-legal issues and patient rights

Nurses achieved an overall mean knowledge score of 3.12 out of 5 (SD = 1.00; median 3, IQR 3–4; range 1–5). For descriptive purposes, knowledge was classified as good (34.8%), moderate (44.4%), or poor (20.9%). Nurses performed well on items concerning patient autonomy (82.4% knew a competent adult can refuse life-saving care) and clinical documentation (72.7% recognized that undocumented procedures are legally vulnerable in court). However, knowledge gaps were evident regarding third-party insurance disclosures (only 30.5% correctly identified consent requirements for NHIS routine billing) and emergency consent protocols (only 52.9% knew emergency care can be initiated without family consent when life is threatened).

Patients demonstrated lower overall knowledge of their rights, with a mean score of 1.70 out of 3 (SD = 0.89; median 2, IQR 1–2; range 0–3); descriptively, 17.9% had good knowledge, 44.5% moderate, and 37.6% poor. While 62.8% knew that explicit permission is required before sharing private illness details with relatives, only 50.7% were aware that a hospital cannot legally block a patient from seeking a second medical opinion. Crucially, only 31.7% of patients were aware of a formal hospital office or procedure for lodging complaints (50.7% were not, and 17.6% were unsure).

### Attitudes toward medico-legal issues

Nurses’ responses to the four attitude statements were mixed. Most agreed (69.0%) that it is their professional and legal obligation to formally report a colleague’s clinical error or near-miss even if it causes friction in the ward, and 64.7% disagreed with the statement that an error causing no visible physical harm creates no ethical or legal need to disclose it to the patient or family (26.2% agreed, 9.1% neutral). Just over half (52.9%) felt that current institutional protections at STH adequately safeguard nurses against an unjustified legal complaint (35.8% disagreed), and 45.5% agreed that keeping up with medical law and documentation rules adds an unfair administrative burden that distracts from patient care (47.1% disagreed).

Patients expressed substantial fear and reluctance regarding formal reporting. Over half (59.7%) agreed that questioning a nurse’s treatment plan could result in poor care, and 49.0% agreed that if a health worker makes a harmful mistake, it is better to “leave it to God” than report it. Nevertheless, 59.3% recognized that taking formal legal action against negligent care is important for overall hospital safety.

### Reported frequencies of medico-legal issues and outcome impacts

Both groups reported frequent occurrences of medico-legal incidents over the preceding six months:

- **Nurses’ reports:** Of 187 nurses, 130 (69.5%) reported having observed or been aware of at least one of the four incidents in the preceding six months (rarely, sometimes or frequently): 61.5% patient falls, injury or pressure ulcers linked to delayed monitoring or inadequate safety protocols; 61.0% medication errors (e.g., wrong time, missed dose, unverified allergy); 58.8% breakdowns in patient privacy; and 50.3% invasive procedures initiated before signed informed consent was filed.
- **Patients’ reports:** Of 290 patients, 188 (64.8%) reported at least one incident: 41.0% had received a medication, injection or test without explanation or consent; 37.6% had called for emergency assistance and been ignored for an unsafe length of time; 26.9% had overheard staff discussing their private medical details; and 25.9% had discovered a mix-up in their care (e.g., a wrong name on a medication package).
- Respondents also reported consequences that they attributed to these incidents. Percentages below use as denominator those who reported at least one incident (because the question applied only to them) and valid responses:
- **Nurses** (n = 126–130 with data): 75.4% reported that incidents led to prolonged hospital stays, 77.8% to worsening of the patient’s condition, and 79.1% to increased financial expense or distress for the patient or family. Expressed as a share of all nurses, these were 53.3%, 54.1% and 54.8%.
- **Patients** (n = 185–187 with data): 43.2% reported extra unplanned days in hospital, 51.1% additional pain, injury or complications, and 52.9% extra spending on unexpected medications, tests or treatments. Expressed as a share of all patients, these were 29.6%, 34.4% and 36.7%. Very few patients who reported no incident reported such consequences (3.0–5.2%).

### Inferential findings

- **Nurses:** Mean knowledge did not differ significantly by gender (female 3.18 vs male 3.03; Mann–Whitney p = 0.22), age group (Kruskal–Wallis p = 0.15), years of experience (p = 0.090), or rank (p = 0.17), although there was a weak negative trend with years of experience (Spearman ρ = −0.16, p = 0.030). Knowledge differed by ward or unit (p = 0.004; means ranged from 2.55 in Female Surgical to 3.89 in Allied Ward, with 11–33 nurses per unit). Nurses who reported formal training on healthcare law or the Patient’s Charter scored higher than those who did not (mean 3.66, SD 0.76 vs 2.87, SD 1.00; Mann–Whitney p < 0.001; Welch t = 6.00, df = 145.7); after adjustment for sex, age and experience, training was associated with a 0.77-point higher score (95% CI 0.50 to 1.05). Trained nurses also more often reported each incident (for example, medication errors 84.7% vs 50.0%).
- **Patients:** Mean knowledge increased with educational level (no formal education 1.43; primary/JHS 1.69; SHS 1.75; tertiary 1.97; Kruskal–Wallis p = 0.010; one-way ANOVA F = 4.42, p = 0.005; Spearman ρ = 0.19, p = 0.001). In adjusted analysis, each higher educational level was associated with a 0.15-point higher score (95% CI 0.05 to 0.25, p = 0.003). Knowledge did not differ significantly by gender (male 1.79 vs female 1.60; p = 0.086), inpatient versus outpatient status (p = 0.27), or hospital unit (p = 0.082), and declined slightly with age group (ρ = −0.13, p = 0.024). Awareness of a formal complaint procedure was associated with educational level (χ^2^= 19.91, df = 6, p = 0.003; 20.0%, 23.4%, 36.3% and 48.3% across the four levels). Agreement that “it is better to leave it to God” than to report a harmful mistake fell with education (58.7%, 54.7%, 46.2% and 35.0%; ρ = −0.15, p = 0.009).
- **Knowledge and reported incidents:** Higher knowledge score was associated with lower odds of nurses reporting procedures started before consent was filed (adjusted OR 0.43 per point, 95% CI 0.28 to 0.65, p < 0.001) and increased financial burden (0.52, 0.35 to 0.79, p = 0.002); both remained significant after Holm correction across the 14 models (adjusted p = 0.001 and 0.023). The other five nurse associations were in the same direction but not significant after correction (Table 1). Among patients, knowledge score was largely unrelated to reported incidents or consequences; a higher score was nominally associated with reporting medication, injections or tests without explanation or consent (adjusted OR 1.46, 95% CI 1.09 to 1.93, p = 0.010), but this did not survive correction (adjusted p = 0.12).

**Table 1.**
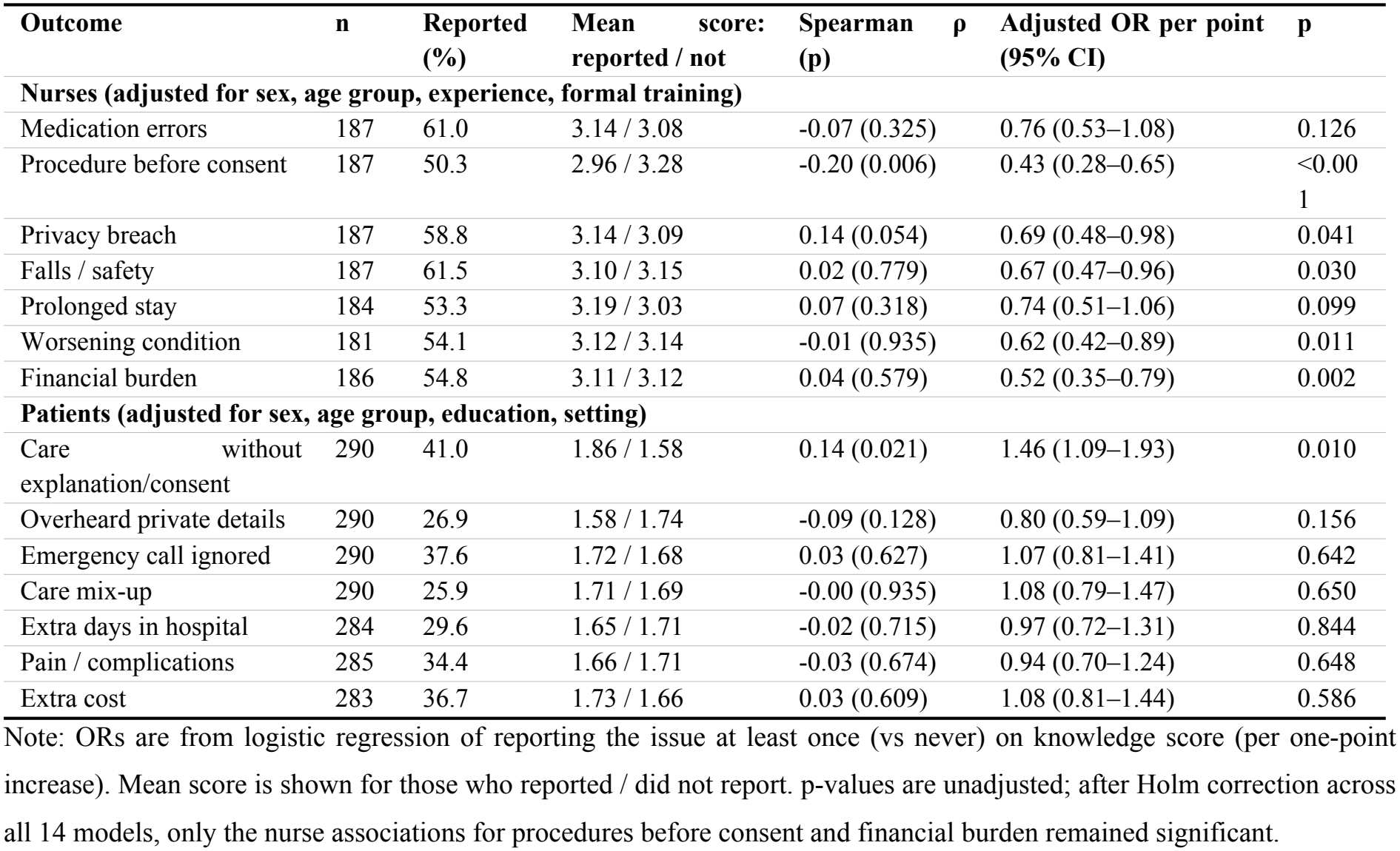
Knowledge score and reported incidents and consequences.

| **Outcome** | **n** | **Reported (%)** | **Mean score: reported / not** | **Spearman ρ (p)** | **Adjusted OR per point (95% CI)** | **p** |
|---|---|---|---|---|---|---|
| **Nurses (adjusted for sex, age group, experience, formal training)** |  |  |  |  |  |  |
| Medication errors | 187 | 61.0 | 3.14 / 3.08 | -0.07 (0.325) | 0.76 (0.53–1.08) | 0.126 |
| Procedure before consent | 187 | 50.3 | 2.96 / 3.28 | -0.20 (0.006) | 0.43 (0.28–0.65) | <0.001 |
| Privacy breach | 187 | 58.8 | 3.14 / 3.09 | 0.14 (0.054) | 0.69 (0.48–0.98) | 0.041 |
| Falls / safety | 187 | 61.5 | 3.10 / 3.15 | 0.02 (0.779) | 0.67 (0.47–0.96) | 0.030 |
| Prolonged stay | 184 | 53.3 | 3.19 / 3.03 | 0.07 (0.318) | 0.74 (0.51–1.06) | 0.099 |
| Worsening condition | 181 | 54.1 | 3.12 / 3.14 | -0.01 (0.935) | 0.62 (0.42–0.89) | 0.011 |
| Financial burden | 186 | 54.8 | 3.11 / 3.12 | 0.04 (0.579) | 0.52 (0.35–0.79) | 0.002 |
| **Patients (adjusted for sex, age group, education, setting)** |  |  |  |  |  |  |
| Care without explanation/consent | 290 | 41.0 | 1.86 / 1.58 | 0.14 (0.021) | 1.46 (1.09–1.93) | 0.010 |
| Overheard private details | 290 | 26.9 | 1.58 / 1.74 | -0.09 (0.128) | 0.80 (0.59–1.09) | 0.156 |
| Emergency call ignored | 290 | 37.6 | 1.72 / 1.68 | 0.03 (0.627) | 1.07 (0.81–1.41) | 0.642 |
| Care mix-up | 290 | 25.9 | 1.71 / 1.69 | -0.00 (0.935) | 1.08 (0.79–1.47) | 0.650 |
| Extra days in hospital | 284 | 29.6 | 1.65 / 1.71 | -0.02 (0.715) | 0.97 (0.72–1.31) | 0.844 |
| Pain / complications | 285 | 34.4 | 1.66 / 1.71 | -0.03 (0.674) | 0.94 (0.70–1.24) | 0.648 |
| Extra cost | 283 | 36.7 | 1.73 / 1.66 | 0.03 (0.609) | 1.08 (0.81–1.44) | 0.586 |

Note: ORs are from logistic regression of reporting the issue at least once (vs never) on knowledge score (per one-point increase). Mean score is shown for those who reported / did not report. p-values are unadjusted; after Holm correction across all 14 models, only the nurse associations for procedures before consent and financial burden remained significant.

## Discussion

The findings of this study indicate that medico-legal issues are commonly reported at Sunyani Teaching Hospital and that respondents attributed adverse patient outcomes to them. While nurses demonstrated moderate legal knowledge regarding patient autonomy and documentation, notable gaps were evident in emergency consent protocols and disclosure to third-party payers. This aligns with broader national findings by Atta-Doku et al. (2024), who observed that while Ghanaian nurses are familiar with the existence of the Patient Rights Charter, detailed comprehension of legal duties remains uneven [10].

Nurses who reported formal training in healthcare law or the Patient’s Charter scored higher than untrained nurses, consistent with training improving knowledge, although the cross-sectional design cannot show this; knowledge did not differ significantly by age, rank or gender. Only 31.6% of nurses reported any formal training, which supports expanding it and evaluating its content and effectiveness. Trained nurses also reported incidents more often, which may reflect a greater ability to recognise them rather than more frequent incidents.

Nurses’ stated attitudes leaned toward transparency: 64.7% rejected the view that an error causing no visible harm need not be disclosed, and 69.0% agreed that reporting a colleague’s error or near-miss is a professional and legal obligation. These responses are more favourable than the defensive, concealment-oriented picture described in the literature [7, 8, 18]. However, about a quarter of nurses (26.2%) held that no-harm errors need not be disclosed, and 45.5% felt that documentation requirements distract from patient care, an attitude associated in other settings with defensive practice [7, 18]. Stated attitudes may also overstate what happens in practice; the high proportion of nurses reporting that they had observed incidents in the preceding six months (69.5%) suggests a gap between attitudes and practice. About half of nurses (52.9%) felt adequately protected against unjustified complaints, so fear of litigation was not universal, although our data did not measure it directly.

From the patient perspective, low awareness of complaint procedures (31.7%) and widespread fear of victimisation (59.7%) represent major systemic barriers. Coupled with religious and fatalistic copings (“leaving it to God”), patients frequently suppress complaints, allowing unsafe clinical practices to persist unaddressed [19].

Among respondents who reported at least one incident, large proportions reported consequences that they attributed to those incidents: 75–79% of nurses and 43–53% of patients reported prolonged stay, worsening of the clinical condition or additional pain or complications, and additional costs. Because both the incidents and their consequences were self-reported and not verified, and because respondents were asked to judge whether the incidents “directly” caused the consequence, these should be read as perceived rather than measured effects. They are nonetheless consistent with World Health Organization reports indicating that unsafe care imposes physical and economic harm on healthcare consumers in low-resource settings [1, 20].

Among nurses, higher knowledge was associated with lower odds of reporting procedures before consent and financial burden, and these associations survived correction for multiple testing; the other nurse associations pointed the same way but were not significant. Because trained nurses were concentrated in a subset of respondents who gave near-identical answers, these findings should be interpreted with caution (see Limitations). Among patients, knowledge was largely unrelated to reported incidents. The one nominal association, in which higher knowledge went with more reports of care given without explanation, did not survive correction and is compatible with better-informed patients recognising such events rather than experiencing more of them, although this interpretation is speculative.

## Limitations

This study was conducted at a single hospital using non-probability (quota and convenience) sampling, so the findings may not be generalisable to other hospitals in Ghana, and selection bias is possible. The cross-sectional design cannot establish causality, and all data were self-reported, so they may be affected by recall bias and social desirability; incidents and their consequences were not verified against clinical records. The knowledge and attitude instruments were short (three to five items) and had low internal consistency, so scores reflect separate topics rather than a single scale. Nurse questionnaires were administered individually. However, many nurses gave identical answers to the knowledge items, and the proportions reporting formal training and reporting no incident varied markedly between subsets of respondents, so independence of responses cannot be assumed. The nurse findings, particularly those on training and reported incidents, should therefore be interpreted with caution. Finally, the analyses were exploratory and adjusted for only a few covariates.

## Conclusions

Medico-legal issues were commonly reported at Sunyani Teaching Hospital and represent a challenge to care quality and patient safety. Nurses showed gaps in knowledge of third-party disclosure and emergency consent, although most endorsed disclosure of errors and reporting of colleagues’ errors. Patients had low awareness of complaint procedures and many feared poor treatment if they challenged care. These were observed alongside self-reported prolonged stays, physical complications, and financial burdens. Addressing these challenges calls for educational, administrative and policy interventions, and for further research with objective outcome measures.

### Recommendations

Based on the findings of this study, the following recommendations are advanced:

1. **Sunyani Teaching Hospital Management:**
  - Institute continuous in-service training programs focusing on emergency consent, professional documentation, patient autonomy, and lawful confidentiality standards, and evaluate the content and effectiveness of existing training [21].
  - Establish transparent, non-punitive incident reporting systems to encourage proactive error reporting and systemic quality improvement rather than individual blame [19, 22].
  - Improve the visibility of patient complaint channels by setting up dedicated patient relations desks and posting clear, multi-lingual informational signage across all clinical wards and outpatient departments [16].
2. **Nurses:**
  - Actively engage in ongoing professional development regarding medical jurisprudence and maintain meticulous, timely clinical documentation [21, 23].
  - Foster open, honest communication with patients regarding clinical procedures, treatment plans, and associated risks to build therapeutic trust [9].
3. **Policy Makers and Regulatory Bodies (MOH, GHS, NMC):**
  - Reinforce national policy guidelines concerning patient rights, informed consent, and open disclosure of adverse events across all healthcare facilities in Ghana [9, 15].
  - Support tertiary health institutions in transitioning toward safety frameworks that prioritize learning, institutional accountability, and blame-free reporting [1, 19].

## Acknowledgments

We thank the nurses and patients who gave us their time and the needed information for this work.

## Data availability

All relevant data are within the manuscript and its Supporting Information files

## Author contributions

**Conceptualization**: Augustine Amoah

**Data curation:** Augustine Amoah, Emmanuel Amankwaah

**Formal analysis:** Augustine Amoah, Emmanuel Amankwaah, Linda Takyiwaa Agyei, Hannah Agyei, Felicia Frimpomaa

**Investigation:** Augustine Amoah, Emmanuel Amankwaah, Linda Takyiwaa Agyei, Hannah Agyei, Felicia Frimpomaa

**Methodology:** Augustine Amoah, Emmanuel Amankwaah, Linda Takyiwaa Agyei, Hannah Agyei, Felicia Frimpomaa

**Project administration:** Augustine Amoah

**Resources:** Augustine Amoah, Emmanuel Amankwaah, Linda Takyiwaa Agyei, Hannah Agyei, Felicia Frimpomaa

**Supervision:** Albert Henyo, Ba-Etilayoo Atinga, Kenneth Afful Adjei

**Validation:** Augustine Amoah, Emmanuel Amankwaah, Linda Takyiwaa Agyei, Hannah Agyei, Felicia Frimpomaa

**Visualization:** Augustine Amoah, Emmanuel Amankwaah, Linda Takyiwaa Agyei, Hannah Agyei, Felicia Frimpomaa

**Writing – original draft:** Augustine Amoah, Emmanuel Amankwaah, Linda Takyiwaa Agyei, Hannah Agyei, Felicia Frimpomaa.

**Writing – review & editing:** Augustine Amoah, Emmanuel Amankwaah

## Supporting information

S1 Dataset. De-identified nurse survey data.

S2 Dataset. De-identified patient survey data.

S3 File. Data dictionary.

S4 File. Questionnaire

## References

1. World Health Organization. Patient safety: making health care safer. Geneva: World Health Organization; 2017.

2. Gostin LO. Global health law. Cambridge (MA): Harvard University Press; 2014.

3. Molelekwa T. South Africa’s medical negligence crisis [Internet]. Think Global Health; 2024 Oct 3. Available from: https://www.thinkglobalhealth.org/article/south-africas-medical-negligence-crisis

4. HeFRA probes death of hit-and-run victim allegedly denied care by three hospitals [Internet]. GhanaWeb; 2026 Feb 17. Available from: https://www.ghanaweb.com/GhanaHomePage/health/HeFRA-probes-death-of-hit-and-run-victim-allegedly-denied-care-by-three-hospitals-2022078

5. JoyNews. Korle Bu interdicts 2 doctors, 2 nurses over alleged refusal of emergency care in fatal hit-and-run case [Internet]. MyJoyOnline; 2026 Feb 23. Available from: https://www.myjoyonline.com/korle-bu-interdicts-2-doctors-2-nurses-over-alleged-refusal-of-emergency-care-in-fatal-hit-and-run-case/

6. Foundation of Health and Allied Sciences (FOHA). Sunyani Teaching Hospital spends one hundred fifty thousand in medico-legal issues [Internet]. Ghana: FOHA; 2024 Apr 18. Available from: https://fohaghana.org/index.php/component/content/article/sunyani-teaching-hospital-spends-one-hundred-fifty-thousand-in-medicolegal-issues?catid=2&Itemid=101

7. Zaher A, Osman YM, Sayed S, Abdelaliem SMF, Alabdullah AAS, Hendy A, et al. When safety becomes the priority: defensive nursing practice and its associated factors among nurses in Egypt; a cross-sectional study. PeerJ. 2025;13:e19005. doi:10.7717/peerj.19005

8. Kwame A. Nurse-patient interactions in a Ghanaian hospital setting: exploring patient rights in clinical communications [dissertation]. Saskatoon: University of Saskatchewan; 2023. Available from: https://harvest.usask.ca/items/fc8a0bc5-874e-4eed-a62b-e5b3e200525a

9. Yawson VY, Mensah EKG. The role of informed consent in clinical practice: bridging legal and medical standards in Africa using Ghana as a case study. Int J Health Sci. 2025;13(6). doi:10.15640/ijhs.v13p6

10. Atta-Doku JF, Abekah-Nkrumah G, Nkrumah J, Adoma PO. Literacy-related factors and knowledge of patient rights charter: evidence from nurses in selected hospitals in Ghana. BMC Nurs. 2024;23(1):60. doi:10.1186/s12912-024-01739-w

11. Oppong KM. Patients’ knowledge of their rights and its impact on hospital admissions at the St. John of God Hospital, Duayaw-Nkwanta, Brong Ahafo Region, Ghana. Educ Sci J Policy Rev Curric Dev. 2019;9(1):64–73.

12. Creswell JW, Creswell JD. Research design: qualitative, quantitative, and mixed methods approaches. 6th ed. Thousand Oaks (CA): SAGE Publications; 2023.

13. Yamane T. Statistics: an introductory analysis. 2nd ed. New York: Harper & Row; 1967.

14. Hariharan S, Jonnalagadda R, Walrond E, Moseley H. Knowledge, attitudes and practice of healthcare ethics and law among doctors and nurses in Barbados. BMC Med Ethics. 2006;7:7. doi:10.1186/1472-6939-7-7

15. Ghana Health Service. Patients’ charter of Ghana. Accra: Ministry of Health; 2018.

16. Ghana Health Service. The patients’ charter. Accra: Ministry of Health; 2002.

17. von Elm E, Altman DG, Egger M, Pocock SJ, Gøtzsche PC, Vandenbroucke JP. The Strengthening the Reporting of Observational Studies in Epidemiology (STROBE) statement: guidelines for reporting observational studies. Lancet. 2007;370(9596):1453–7. doi:10.1016/S0140-6736(07)61602-X

18. Golitaleb M, Safdari A. Defensive practices in contemporary nursing: implications, challenges, and adaptive responses. Int J Afr Nurs Sci. 2026;24:100935. doi:10.1016/j.ijans.2025.100935

19. Opoku-Agyakwa M, Osei A. Exploring the causes of low reporting of medico-legal issues in Ghana: perspectives of key informants in the health sector. Postgrad Med J Ghana. 2024;13(2):58–63. doi:10.60014/pmjg.v13i2.364

20. World Health Organization. Patient safety [Internet]. Geneva: World Health Organization; 2023 Sep 11 [cited 2026 Nov 1]. Available from: https://www.who.int/news-room/fact-sheets/detail/patient-safety

21. Lim H, Yi Y. Effects of a web-based education program for nurses using medical malpractice cases: a randomized controlled trial. Nurse Educ Today. 2021;104:104997. doi:10.1016/j.nedt.2021.104997

22. Afaya A, Konlan KD, Kim Do H. Improving patient safety through identifying barriers to reporting medication administration errors among nurses: an integrative review. BMC Health Serv Res. 2021;21:1156. doi:10.1186/s12913-021-07187-5

23. Wang X, Xiao H, Xing Y, Yuwen W, Yu J, Shang S, et al. Clinical nurses’ legal roles, challenges, and responses to enabling legislation in China: a qualitative study. BMC Nurs. 2024;23(1):768. doi:10.1186/s12912-024-02412-y

